# Divergent Effects of Neuroanatomical Variation on Psychiatric Disorders Estimated by Mendelian Randomization

**DOI:** 10.64898/2026.12.11.26370279

**Authors:** Shane O’Connell, Saikat Banerjee, Dara M Cannon, David Knowles, Niamh Mullins

## Abstract

**Background:** The degree to which psychiatric disorders with shared genetic liability have similar patterns of causal relationships with brain imaging phenotypes is unknown. Understanding and characterizing brain regions that affect and are affected by psychiatric conditions is of great interest from a research, mechanistic, and clinical standpoint.

**Methods:** We carried out bi-directional Mendelian randomization using GWAS results across 246 heritable brain magnetic resonance imaging (MRI) phenotypes from the UK Biobank and ten psychiatric disorders using the *GSMR2* package. We applied a novel graphical lasso operation to the resultant causal estimates to derive direct causal estimates conditional on every other included phenotype.

**Results:** We found divergent causal effectors of each disorder across solutions, indicating that shared genetic liability and symptom profiles do not always imply shared patterns of neuroanatomical variation. We observed comparable trends in the opposite direction, whereby the brain regions affected by each disorder differed substantially.

**Conclusions:** Our findings inform a revised understanding of the causal relationships between neuroanatomical variation and psychiatric outcomes.

## 1 Introduction

Psychiatric disorders impose significant public health burdens, with debilitating consequences that greatly impair quality of life [1, 2]. The characterization of their genetic architectures via genome wide association studies (GWAS) has become a major research topic in recent years, resulting in multiple large scale studies across a broad spectrum of disorders [3, 4, 5, 6]. The advent of large consortia such as the Psychiatric Genomics Consortium has facilitated robust estimation of the effect of millions of single nucleotide polymorphisms (SNPs) on various conditions using ever-increasing sample sizes. This deluge of data has further facilitated the genetic analysis of granular subphenotypes, associated symptoms, and common comorbidities [7, 8, 9]. One such data modality that has been linked to psychiatric disorders is neuroanatomical variation [10]. In particular, the study of brain variation using neuroimaging approaches enables straightforward and non-invasive measurements of gross and functional neuroanatomy. The concurrent advent of biobanking initiatives has allowed researchers to quantify these measurements at scale [11]. These data are valuable for the study of psychiatry given that the brain is a shared tissue across vastly different disorder pathologies. Understanding how the brain affects psychiatric risk, and conversely how psychiatric presentation can influence neuroanatomy is of great interest from a mechanistic and clinical perspective.

The measurement of SNP effects on both psychiatric disorders and neuroimaging variation presents a unique opportunity to investigate this question using Mendelian randomization (MR) [12, 13]. MR approaches leverage SNP effects on an exposure to estimate the causal effect of an exposure on an outcome. This mitigates biases and confounding arising from observational experimental frameworks by exploiting the random segregation of alleles at birth within populations, thus mimicking a randomized controlled trial. This is especially useful in the context of neuroimaging and psychiatry, as alternate causal experiment frameworks are infeasible [14].

Here, we investigate three related ideas using MR analyses which can inform our understanding of how psychiatric disorders interact with neuroanatomy. We aim to quantify 1) the extent to which variation in neuroanatomical measures affects psychiatric outcomes, 2) the extent to which psychiatric disorders affect neuroanatomical variation, and 3) the similarity of estimated causal neuroimaging profiles across genetically-similar psychiatric disorders. To this end, we carried out large-scale, robust, bi-directional MR analysis across heritable brain imaging phenotypes and ten common psychiatric disorders with partially-shared genetic architectures: bipolar disorder (BD), schizophrenia (SCZ), major depressive disorder (MDD), attention-deficit hyperactivity disorder (ADHD), alcohol use disorder (AUD), tobacco use disorder (TUD), cannabis use disorder (CUD), generalized anxiety disorder (ANX), post-traumatic stress disorder (PTSD), and suicidal behavior (SB) [6, 3, 4, 5, 8, 15, 16, 17, 18, 19]. We focus on these psychiatric disorders given their severity, incidence rate, frequency as comorbidities of multiple other psychiatric disorders [20] and the availability of well-powered GWAS results. Estimation of these causal relationships can inform the mechanisms by which brain neuroanatomical variation affects psychiatric disorders, identify relevant exposures for biomarker research, and drug development efforts [21]. Furthermore, we accounted for correlated causal effects and the potential role of mediators within our panel of selected phenotypes by applying inverse sparse regression to estimated matrices to derive *direct* causal estimates of one phenotype on another [22, 23].

## 2 Methods and Materials

We obtained GWAS summary statistics from [24] for 246 brain imaging derived phenotypes (henceforth referred to as IDPs) from the UK Biobank. We arrived at 246 brain imaging phenotypes by taking the same panel of phenotypes in [25]; secondly, we used Claude to identify potentially redundant IDPs that capture the same information [26]. Claude identified 54 potential duplicate IDPs which mainly indexed the same brain measure across different atlases (Table S1). These potential duplicates were removed after manual review; namely, entries deemed to be capturing the same information using different atlases were pruned, with one being kept. For instance, we kept only entries from the Desikan-Killiany-Tourville atlas, and only kept tractography measures estimated using ProbtrackX. For ten psychiatric disorders, we downloaded summary statistics from their associated publications from the Psychiatric Genomics Consortium (PGC) (Table 1). The phenotypes are described in Table 1. Each psychiatric GWAS defined cases according to internationally recognized clinical standards, such as the Diagnostic and Statistical Manual of Mental Disorders [27] or International Classification of Disease codes. All GWAS comprised individuals of European genetic ancestries. Instruments (i.e., genetic variants) were chosen by clumping summary statistics with *PLINK 1*.*9* against the Haplotype Reference Consortium European Population reference with the following parameters: linkage disequilibrium (LD) threshold *r*^2^ *>* 0.001, window size 10, 000 kb, *P* ≤ 5*e*^−8^ [28]. Phenotypes with ≥10 instruments were kept for MR. For brain imaging measures, SNP coefficients represented the dosage effect of the effect allele with standardized unit differences on the imaging measure. For each psychiatric condition, SNP coefficients describe the natural logarithm dosage effect of the effect allele on the odds of the disorder. Our total phenotype count for bidirectional MR was 256 (246 IDPs plus ten psychiatric disorders).

**Table 1:**
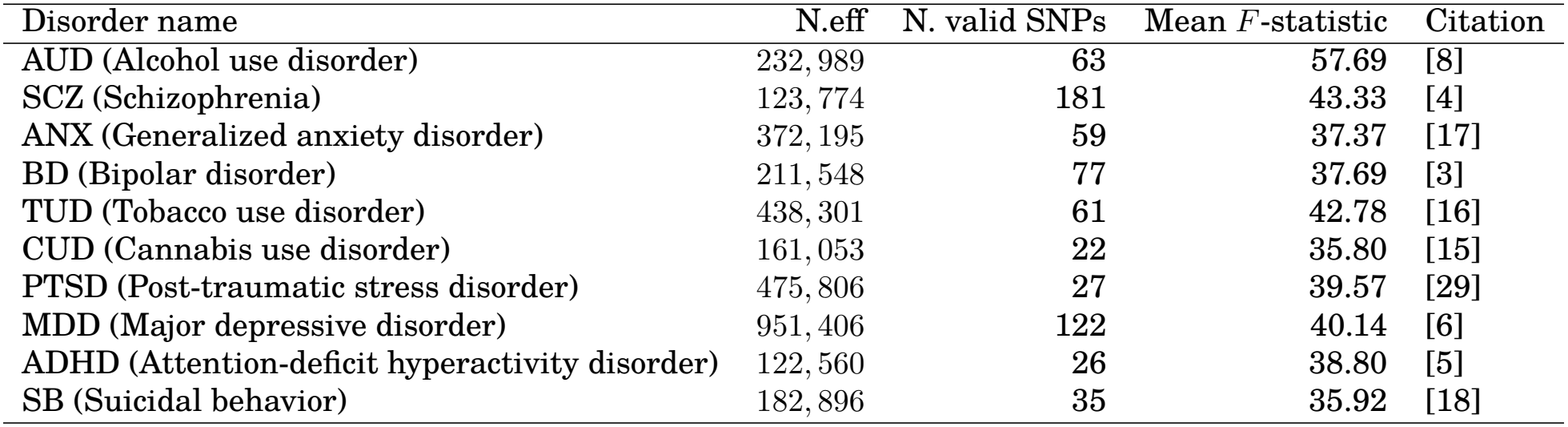
Effective sample size, number of valid SNPs and mean *F*-statistic by disorder.

| Disorder name | N.eff | N. valid SNPs | Mean *F*-statistic | Citation |
|---|---|---|---|---|
| AUD (Alcohol use disorder) | 232, 989 | 63 | 57.69 | [8] |
| SCZ (Schizophrenia) | 123, 774 | 181 | 43.33 | [4] |
| ANX (Generalized anxiety disorder) | 372, 195 | 59 | 37.37 | [17] |
| BD (Bipolar disorder) | 211, 548 | 77 | 37.69 | [3] |
| TUD (Tobacco use disorder) | 438, 301 | 61 | 42.78 | [16] |
| CUD (Cannabis use disorder) | 161, 053 | 22 | 35.80 | [15] |
| PTSD (Post-traumatic stress disorder) | 475, 806 | 27 | 39.57 | [29] |
| MDD (Major depressive disorder) | 951, 406 | 122 | 40.14 | [6] |
| ADHD (Attention-deficit hyperactivity disorder) | 122, 560 | 26 | 38.80 | [5] |
| SB (Suicidal behavior) | 182, 896 | 35 | 35.92 | [18] |

A summary of our workflow is presented in Figure 1. The successful application of MR is dependent on three assumptions: 1) the relevance criterion, whereby genetic instruments are strongly associated with the exposure; 2) independence, whereby the genetic instruments are only associated with the outcome via the exposure; and 3) the exclusion restriction, whereby genetic instruments are independent of other factors that affect the outcome [30]. We followed the STROBE (Strengthening the Reporting of Observational Studies in Epidemiology)-MR guidelines to ensure robustness of our results (Supplementary Materials) [31]. We calculated *F*-statistics per phenotype using their valid instruments to test for the presence of weak instrument bias, ensuring that every phenotype had a mean *F*-statistic of ≥ 10 (Table 1). We carried out Generalized Summary Mendelian Randomization using the *GSMR2* package [32] for every forward and reverse pair of phenotypes, totaling 65,280 independent tests with the following parameters: heterogeneity in dependent instruments (HEIDI) p-value threshold = 0.01, LD *r*^2^ threshold = 0.05, LD false discovery rate (FDR) threshold = 0.05. As detailed in [25], we used the discovery set from [24] (*N* ≈ 22, 000) for every exposure experiment and the replication set (*N* ≈ 11, 000) for every outcome experiment to eliminate sample overlap in IDP-to-IDP experiments. For consistency, we also used the discovery set for experiments where psychiatric disorders were the outcome and the replication set for experiments where psychiatric disorders were the exposure. We corrected for multiple testing using the Benjamini-Hochberg method and set our significance threshold at *Q* ≤ 0.01. We carried out a suite of sensitivity analyses, including leave-one-instrument-out experiments, negative controls, and multiple other MR methods using the *TwoSampleMR* package [33](Table S2). Briefly, these methods included the inverse-variance weighted method, the simple mode, the weighted mode, the weighted median, and MR-Egger regression [34, 35, 36, 37]. Our negative control experiments used every significant exposure per pair in a test of phenotype effect on natural hair color [38, 39]. Finally, we carried out heterogeneity tests where applicable using the *mr heterogeneity* function to determine whether or not the Egger intercept was significant. We also developed an R shiny web app to summarize all sensitivity experiments (https://oconnell-s.shinyapps.io/app_with_brain/, [40])

**Figure 1:**
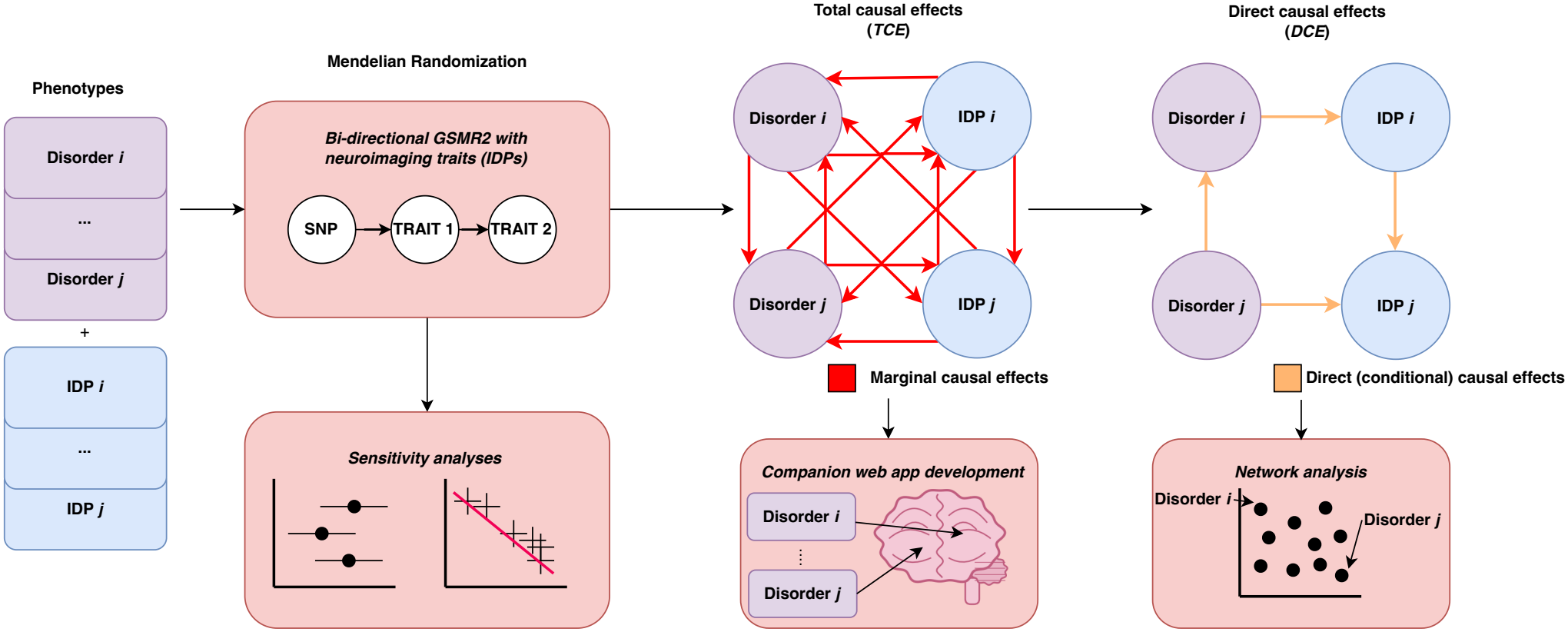
Workflow of experimental process. Disorders and imaging derived phenotypes (IDPs) are clumped according to details in the methods section, ran through *GSMR2*, and examined as networks. *inspre* is then applied to the resultant marginal causal effects to obtain direct effect estimates.

Using the resultant causal effects from the forward and reverse MR analyses, we performed random effects meta-analyses within the five most ubiquitous IDP categories in both directions using the *metafor* package [41]. IDP categories were inherited from [13]. We constructed a matrix of estimated causal effects, which we term the total causal effects matrix (TCE, 256 × 256 phenotypes) detailing the effect of every phenotype on every other. Causal estimates from MR analyses index the marginal (total) causal effect of an exposure on an outcome. These effects may be mediated by other factors. As previously detailed in [25], we applied inverse sparse regression using the *inspre* package [23] to the TCE matrix to obtain estimates of the direct effect of each phenotype on the other, which we term the direct causal effects matrix (DCE). Briefly, *inspre* carries out a regularized graphical lasso regression on a causal matrix, yielding a sparse precision-matrix-like matrix corresponding to the DCE. Where the graphical lasso estimates a sparse underlying precision matrix from a covariance matrix, *inspre* estimates a sparse underlying DCE matrix from a TCE matrix. Graphical lasso can be thought of as estimating an undirected graph, where *inspre* estimates a *directed* graph corresponding to causal directions of effect. Non-zero entries in the DCE represent the DCE of one phenotype on another having accounted for mediation via other phenotypes.

We applied singular value decomposition to the DCE matrix of exposures and outcomes to derive latent factors. With the resultant *U* and *S* matrices, we obtained principal components, where each exposure vector for a phenotype (its estimated causal effect on every other phenotype) had a component value. Next, we derived squared cosine values for each principal component, which describe the relative effect of a factor on a sample. Briefly, this can be obtained by the following procedure;

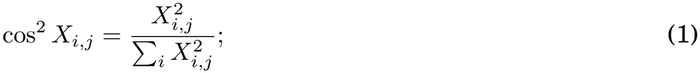

where the squared principal components (*X*^2^, indexed by *j*) are divided by the sum of the squared principal components along the rows (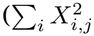, where *i* indexes row position), which correspond to traits. Thus, the squared cosine value represents the relative contribution of a component *j* on a sample *i*. In our framework, groups of traits with similar causal exposure profiles are more likely to be loaded on by the same components. This metric provides an empirical framework by which to assess the similarity of causal exposure profiles across traits. We noted the principal component with the strongest loading on each psychiatric disorder and derived factor plots of discriminative principal components.

The application of *inspre* assumes that all effects are reported on the same scale. For neuroimaging-on-neuroimaging pairs, this condition is already satisfied; however, the inclusion of a binary phenotype as either the exposure or the outcome paired with a brain phenotype means that the effect described inherits a different scale [42]. To establish a unified scale, we applied an approximation of the Gillett liability scale transformation to marginal causal estimates [43]. Briefly, using a standard liability threshold model, we obtain a scaling constant *c* by making use of the disorder’s population prevalence, termed *K*:

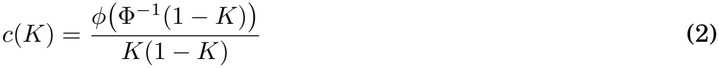

Here, *ϕ* is the probability density function, and Φ^−1^ is the inverse cumulative density function. Using *c*(*K*), and taking advantage of the link between the logistic and liability distributions, we can scale the resultant MR estimate according to where the binary trait is placed in the equation. Generally, a log odds effect size, written in terms of the liability threshold model, is approximately equal to

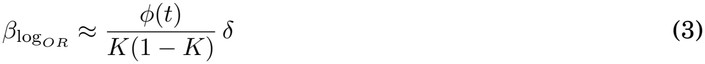

where *δ* is a unit shift in the liability threshold distribution, and *t* is the threshold value on the liability scale for prevalence *k* (given by Φ^−1^(1 − *K*) in 2). Taking a simple Wald ratio estimate, whereby the marginal causal effect is given by

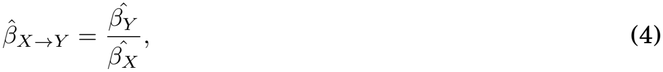

we can transform the estimate if it contains binary estimates by making use of *c*(*K*). Combining 3 with 2 shows that *β*_log *OR*_ is approximately equal to *β*_*liab*_ × *c*(*K*), which we can determine trivially with a population prevalence *K*. Thus, SNP estimates on the natural logarithm scale can be divided by *c*(*K*) to obtain *β*_*liab*_; applying this to 2, we can scale causal estimates to a unified quantitative scale. For binary exposures, we multiply the resultant causal estimate and its standard error by *c*(*K*) (given that *β*_*Y*_ *÷ β*_*X*_ */c*(*K*) = *β*_*X*→ *Y*_ × *c*(*K*)); for binary outcomes, we divide resultant causal estimates and their standard errors by *c*(*K*). For binary exposures acting on binary outcomes, we multiply resultant estimates and their standard errors by *c*(*K*_*X*_ )*/c*(*K*_*Y*_ ). Note that this transformation does not alter test statistics and is equivalent to applying the transformation from [43] to every SNP before carrying out MR. We inherited population prevalence estimates (*K*) from disorder GWAS source papers (Table 1, BD: 2%, MDD: 15%, SCZ: 1%, ADHD: 5%, ANX: 20%, AUD: 32.6%, CUD: 2%, PTSD: 15%, SB: 2%, TUD: 12.5%).

## 3 Results

### 3.1 FDR-significant effects of disorders on imaging phenotypes

We found 22,831 FDR-significant estimated causal pairs at *Q* ≤ 0.01. Of these pairs, 238 contained a psychiatric disorder as either an exposure or an outcome (but not both an exposure and an outcome). Ten pairs of 238 indexed the effect of a psychiatric disorder on a brain imaging phenotype (Figure 2A). We observed that 6 pairs spanned three distinct brain regions across disorders (parstriangularis, internal capsule, and lateral occipital cortex). Increased genetic liability to MDD and ADHD was associated with decreased contrast intensity in the left and right hemispheric parstriangularis respectively (*β*_*liab*_ = −0.327, 95% CI [ −0.539, −0.115]; *β*_*liab*_ = −0.332, 95% CI [ −0.538, −0.125]). Similarly, increased genetic liability to MDD and ADHD respectively is associated with increased mean orientation dispersion index in the right and left hemispheric internal capsule (Figure 2A, 2B; *β*_*liab*_ = 0.339, 95% CI [0.126, 0.551]; *β*_*liab*_ = 0.396, 95% CI [0.195, 0.598]). Increased genetic liability to SCZ was associated with increased white-gray matter intensity in the right and left hemispheric lateraloccipital (Figure 2A). However, sensitivity experiments revealed that significant disorder on IDP effects may be in violation of one or more MR assumptions (https://oconnell-s.shinyapps.io/app_with_brain/). Specifically, we found that MDD and ADHD had significant estimated effects on natural hair color, suggesting that instruments associated with both exposures may be subject to cryptic population stratification or horizontal pleiotropy; SCZ and PTSD effects lost significance upon exclusion of a single SNP; only the SB effects on fractional anisotropy in the superior cerebellar peduncle and contrast intensity in the left hemispheric insula survived all sensitivity experiments (Figure 2A,2B, *β*_*liab*_ = −0.457, 95% CI [ −0.744, −0.169]; *β*_*liab*_ = 0.479, 95% CI [0.188, 0.769], respectively). We summarized all forward and reverse results across 6 applied MR methods and all sensitivity experiments in a Shiny app (https://oconnell-s.shinyapps.io/app_with_brain/, Table S2 for all pairs surviving sensitivity experiments and FDR correction).

**Figure 2:**
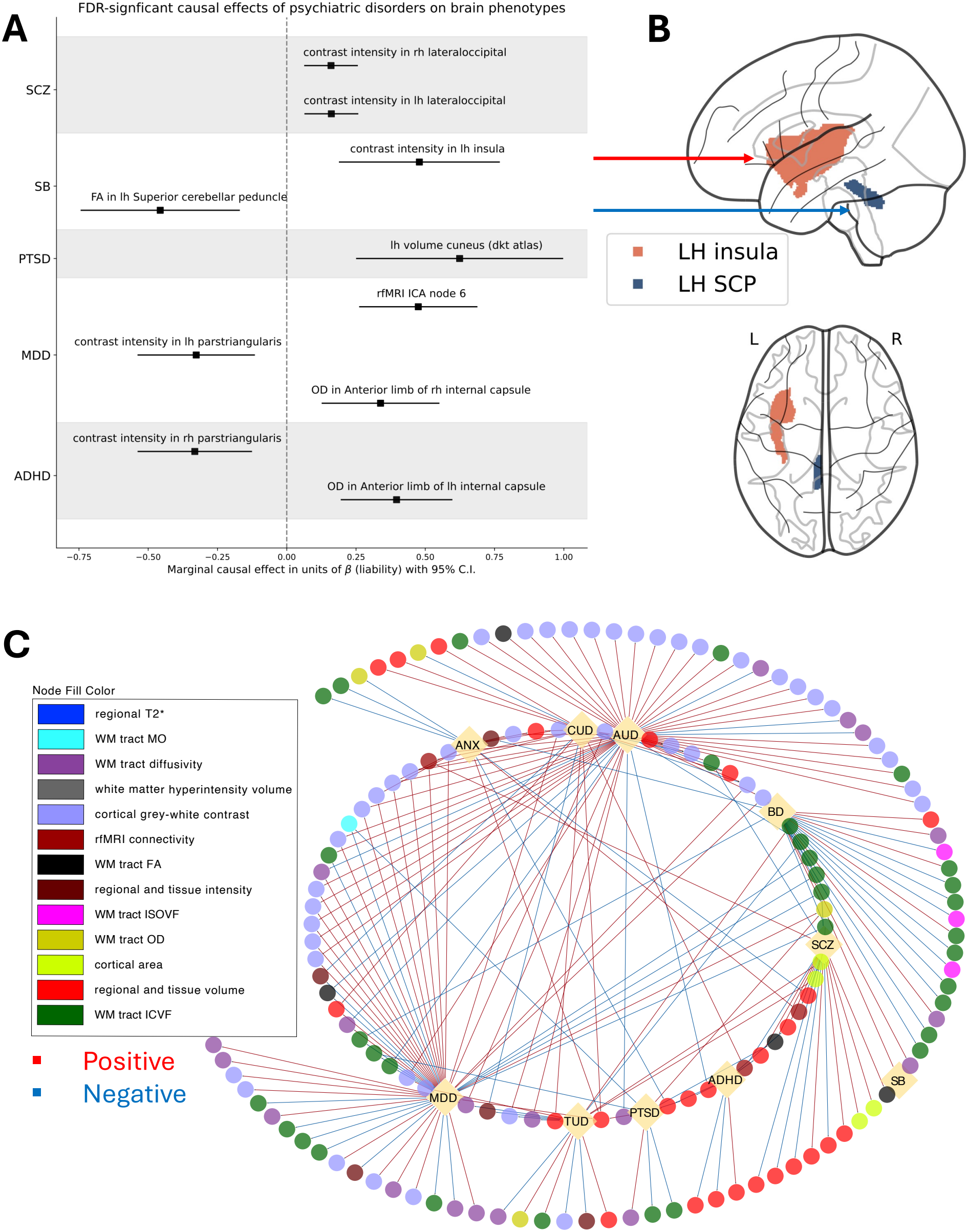
**A**: Forest plot of FDR-significant pairs describing a disorder effect on an imaging phenotype. The phenotype in question is labeled above the point estimate; the y-axis denotes the exposure disorder; the x-axis describes the marginal causal effect on the liability scale. Thus, the interpretation is per standardized unit increase in the liability distribution of the exposure disorder, a unit increase of the described magnitude is estimated. **B**: Brain schematic of the location of the insula and superior cerebellar peduncle in the left hemisphere; these two regions were estimated to be affected by SB and survived all additional sensitivity experiments. Red and blue arrows from A to B denote positive and negative effects respectively. **C**: Network plot of FDR-significant IDP effects on disorders sorted by degree and colored by category. Inner ring phenotypes are estimated to affect more than one disorder; outer ring phenotypes are estimated to only affect one disorder. Red arrows indicate positive (risk increasing) effects and blue arrows index negative effects. Nodes are colored according to IDP category.

### 3.2 FDR-significant effects of imaging phenotypes on disorders

We constructed a network of the remaining 228 pairs where an IDP was acting on a psychiatric disorder and grouped results according to phenotype category (Figure 2C). We found increases in contrast phenotypes were primarily associated with AUD and MDD; BD was primarily affected by neurite density phenotypes; SCZ was affected most often by regional and tissue volume phenotypes. We sorted our resultant network by degree, whereby the inner circle is comprised of phenotypes affecting more than one disorder and the outer ring phenotypes are only estimated to affect one disorder (Figure 2C). After applying sensitivity experiments, we found that 46 pairs were robust to all applied tests. Namely, we found 18 effectors of AUD, 7 effectors of MDD, 5 effectors of BD, and 4 effectors of PTSD. We summarized results in an interactive brain dashboard which facilitates the visualization of several disorders at once using *ggseg* (https://oconnell-s.shinyapps.io/app_with_brain/, Brain 3D tab). Specifically, we found that increased genetic liability to increased contrast intensity in the left hemispheric supramarginal and right hemispheric precentral was associated with increased odds of AUD in 6 out of 6 considered MR methods. However, we note that the heterogeneity of both sets of instruments was significant as estimated from Cochran’s *Q* statistic, although both pairs did not have significant Egger intercepts (and were statistically significant in Egger regression, https://oconnell-s.shinyapps.io/app_with_brain/) Additionally, we found that increased mean orientation dispersion was estimated to increase the odds of TUD in all considered MR methods; again, this pair had significant heterogeneity in instruments but no significant Egger intercept.

### 3.3 Meta-analyzed bidirectional relationships between disorders and brain functional categories

Next, we performed meta-analyses of disorder effects on IDP categories and vice versa using a random effects model (Figure 3). We restricted this analysis to the five most ubiquitous categories in terms of number of phenotypes (cortical area, regional and tissue volume, cortical grey-white contrast, cortical area, WM tract diffusivity, and WM tract ICVF) along with all IDPs. We observed that increased genetic liability to AUD was associated with significant differences in 5 out of 6 categories (only non-significant estimated effect: regional and tissue volume). We observed the same pattern in the opposite direction, with increases across category values associated with significantly increased or decreased genetic liability to AUD (Figure 3). We also observed that increased genetic liability to MDD was associated with significant differences in every category except cortical area; conversely, increased category values were associated with significant differences in genetic liability to MDD across every considered category. We observed several bidirectional category-disorder relationships; for instance, increased genetic liability to AUD was associated with overall increases in cortical area, whereas genetically-predicted increases in cortical area were protective for AUD (Figure 3). Overall, we found that genetically-predicted differences across all IDPs were estimated to have significant effects on every disorder except SCZ. After correcting for multiple testing with a Bonferroni adjustment, we found 25 significant effects of disorders on categories, and 22 significant effects of categories on disorders (Table S3).

**Figure 3:**
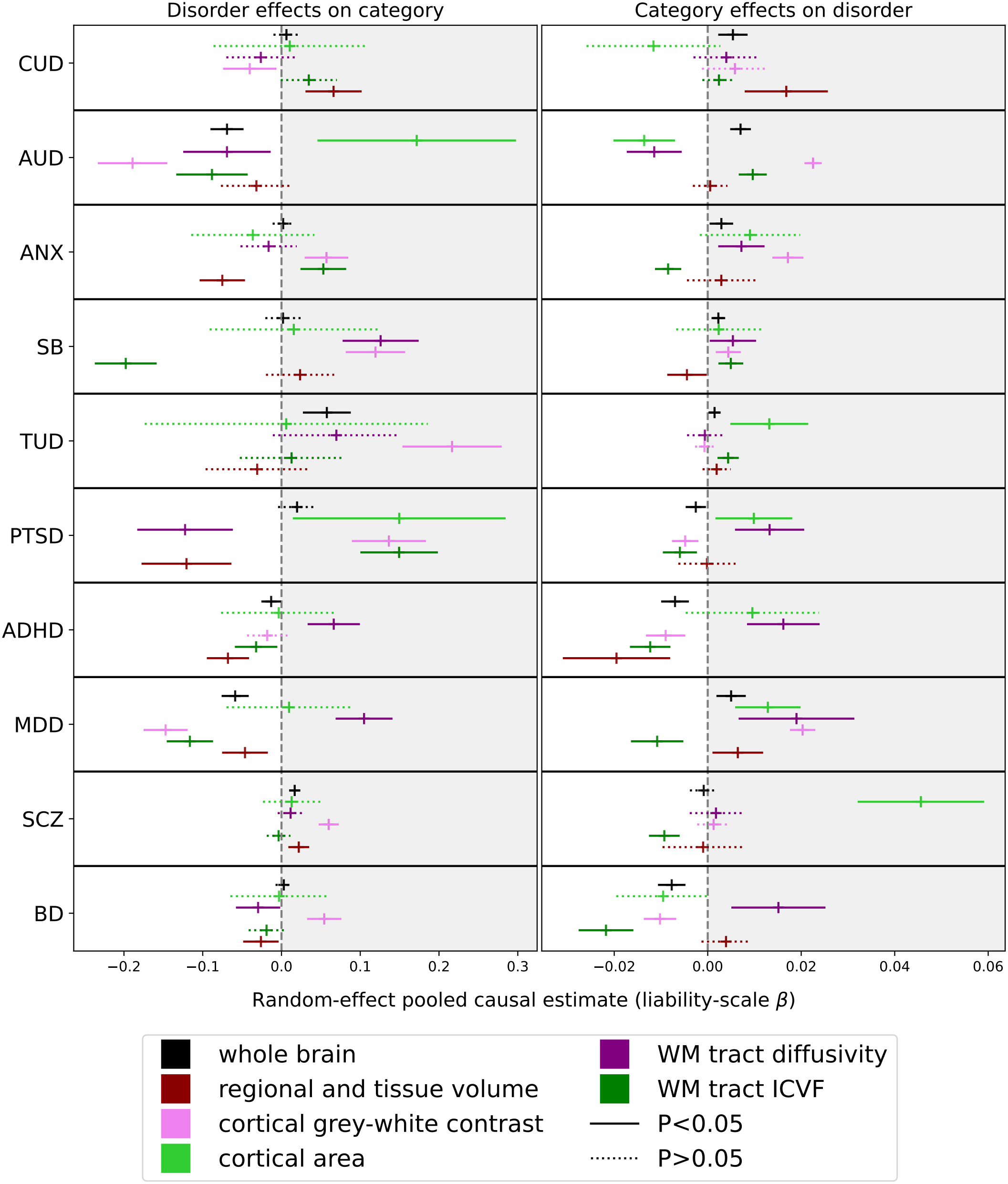
Results from a random effects meta-analysis of marginal causal effects stratified by IDP category. The left panel describes disorder effects on categories and the whole brain; the right panel describes the effect of categories (and the whole brain) on disorders. Dashed lines indicate non-significance; solid lines indicate nominal significance (*P <* 0.05). The y-axis indicates the disorder either as the exposure or outcome. The x-axes describe the causal effect on the liability scale (note that the liability scale transformation does not change the significance of the original point estimate).

### 3.4 Divergent direct causal effect estimates of IDPs on psychiatric disorders

We fit *inspre* to the full matrix of total causal effects, and found a solution with 17% non-zero values. We observed that all psychiatric disorder on IDP effects but two (both with MDD as the exposure) were set to zero. A principal components analysis of IDP direct causal estimates on the ten disorders revealed distinct clustering of disorders across five components (Figure 4A). We found that principal component one explained 32% of variation in the matrix, with TUD and MDD having the most distinct component values along this axis of variation. We found that the primary determinant of activity in the first two principal components emanated from direct causal effect estimates in the grey-white contrast phenotype category (Figure 4B); we also noted that principal component two values were most divergent in BD and AUD (Figure 4A). Examining the non-zero direct causal effectors of each disorder revealed large degrees of heterogeneity at the category level (Figure 4D). We observed that pie charts of categories effecting MDD and AUD were visually similar, with the same placement of the top three categories (grey-white contrast, WM tract ICVF, and WM tract diffusivity); however, MDD and AUD largely did not cluster together along the first five principal components (Figure 4D, 4A). In our direct causal effects estimate solution, we noted that several FDR significant disorder-on-disorder effects were set to zero, suggesting that the effect of the exposure on the outcome could be explained by other included phenotypes. Specifically, we observed 32 distinct disorder-on-disorder pairs where direct causal effect estimates were zero. Of these pairs, 7 indexed the effect of a disorder on ADHD, 6 described the effect of AUD on a disorder, and another 5 described the effect of PTSD on a disorder (Table S4). We assembled the non-zero direct causal estimates of disorders on other disorders in a network (Figure 4C). We observed that MDD had the largest overall degree, with estimated direct effects on every disorder except CUD, and TUD.

**Figure 4:**
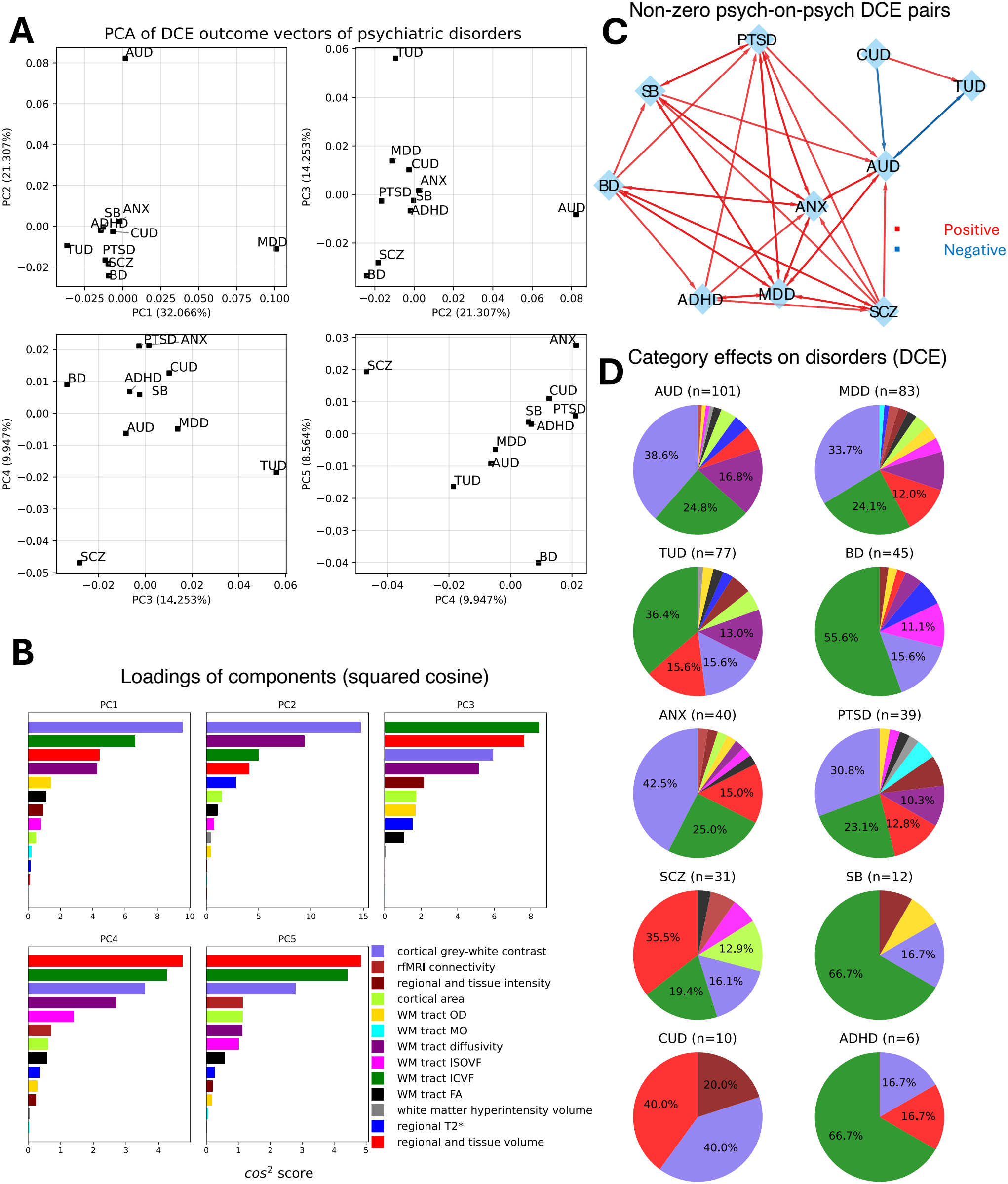
**A**: Four panel scatter plots describing the first five principal components of a decomposition of disorder outcome vectors in the direct causal effects space resulting from *inspre*. The x and y-axes display a principal component and its subsequent orthogonal principal component, with the variance explained described in parentheses. **B**: Squared cosine scores of the components from A, aggregated at the IDP category level, representing how strongly a category determines the activity of a component. The y-axis denotes the category (colored in the legend), and x-axis describes the raw squared cosine value. **C**: Network plot of disorder-on-disorder pairs with non-zero effects in the direct causal effects solution sorted by degree from the bottom counter-clockwise. Red arrows denote a positive effect and blue arrows denote a negative effect. **D**: Pie charts of non-zero effectors of disorders; percentages emanate from a summation of the number of phenotypes in that category effecting that disorder divided by the total number of phenotypes. The total number of phenotypes with non-zero effects on the disorder is denoted next to the disorder name. Colors of categories are inherited from the legend in B.

## 4 Discussion

We carried out over 65, 000 MR tests on psychiatric disorders and IDPs in compliance with STROBE-MR guidelines and found 238 disorder-brain imaging phenotype pairs that survived stringent multiple testing corrections (*Q* ≤ 0.01). We observed 10 significant disorder-on-IDP effects compared to 228 significant IDP-on-disorder effects (Figure 2). After an array of sensitivity experiments, 48 pairs of our FDR-significant experiments remained, 46 of which described the effect of a brain IDP on a disorder. Increased genetic liability to suicidal behavior was associated with increased grey-white contrast intensity in the left hemispheric insula and decreased fractional anisotropy in the left hemispheric superior cerebellar peduncle (Figure 2A). A previous review observed inconsistent results in studies of white matter microstructural variation in individuals exhibiting suicidal behaviors, but decreased fractional anisotropy has been previously observed in the prefrontal cortex [44]. A recent ENIGMA study of individuals with a history of suicide attempt also reported decreased fractional anisotropy across multiple regions relative to clinical controls [45]. However, this study did not directly measure fractional anisotropy in the cerebellar peduncle, making direct comparison difficult. Decreased fractional anisotropy can be interpreted as increased isotropy of water molecules in that region, implying decreased cellular organization; however, studies investigating the coincidence of fractional anisotropy changes with psychiatric disorders are limited. Additionally, the downstream consequences of white matter microstructural disorganization in the cerebellar peduncle are currently unknown. Increased grey-white contrast (interpreted as the sharpness of the structural boundary between grey matter and white matter) has been postulated to represent altered myelination or cellular abundance, and has been previously observed in both BD and SCZ cohorts [46]. Similarly, studies of contrast differences in SB are lacking. However, the insula is thought to be an important region across multiple psychiatric disorders; a previous review observed widespread variation across studies and insula measurements between psychiatric disorders and controls [47]. Further work is required to develop a comprehensive model of how brain variation can affect thought processes and actions in the context of psychiatry, and moreover how to triangulate other lines of evidence to falsify these results outside of the MR framework [48].

Strikingly, we found more FDR-significant effects of IDPs on psychiatric disorders than vice versa; namely, we found 18 effectors of AUD, 7 effectors of MDD, 5 effectors of BD, and 4 effectors of PTSD, all of which were robust to several sensitivity experiments and significant in at least 2 of 6 MR methods (Table S2, Web app, https://oconnell-s.shinyapps.io/app_with_brain/). All effectors of AUD were contrast phenotypes and were risk increasing, suggesting that increased genetic liability to sharper contrast between grey and white matter across multiple regions is associated with increased genetic liability to AUD. This finding is further reflected in our meta analysis, whereby cortical grey-white contrast increases was associated with increased liability to AUD (Figure 3). Recent studies have described increased grey-white contrast as an indication of reduced intracortical myelin [49, 50]. A GWAS of grey-white contrast in over 40, 000 UKB individuals found that genes associated with this quantity are involved in neural cell development, homeostasis, and ion transport [51]. The degree to which such cellular differences may affect substance use disorder phenotypes and other psychiatric conditions is currently unknown, and should be investigated further.

A stable *inspre* solution set all but two disorder-on-IDP pairs to zero. Importantly, a zero entry does not preclude an effect of disorders on IDPs; rather, it indicates that given the properties of the input matrix, a direct effect of disorders on IDPs is not supported. This may owe to disorder exposure vectors being much noisier in terms of the standard error of their marginal effects; this is reflected in the fact that there are far fewer FDR-significant effects of disorders on IDPs than vice versa. Generally, we found large variation in the outcome vectors of psychiatric disorders in the estimated direct effects space (Figure 4A). Each of the first five principal components split different disorders along multiple axes; namely, principal component one split BD and AUD, and activity was primarily driven by grey-white contrast phenotypes and neurite density (white matter tract ICVF). Examining estimated direct effectors of both AUD and BD reveals that both are mainly affected by both categories in varying percentages (Figure 4D). Namely, 17 out of 18 contrast marginal effects surviving sensitivity experiments had a nonzero effect in the direct causal effects space, suggesting that given the set of included marginal pairs, many contrast phenotypes are estimated to have a direct effect on AUD. Moreover, the category composition of direct effectors of disorders reveals widespread heterogeneity (Figure 4D); despite visual similarity between certain phenotype pie charts (such as MDD and AUD), both phenotypes rarely cluster together along the primary axes of variation in principal components analysis (Figure 4A).

Interestingly, we found 32 FDR-significant disorder-on-disorder pairs where the marginal effect was set to zero in our estimated direct causal effects solution; these pairs may be explained by marginal effects of another included phenotype and deserve further consideration (Table S4). Conversely, MDD was estimated to have bidirectional direct causal links with 7 other disorders (Figure 4C), suggesting that conditional independence from all included causal pairs. Crucially, *inspre*’s optimization is built upon stability at a network level, which impairs interpretation of single pair estimates; we therefore urge researchers to exercise caution in the reading of these results.

Our work bears several limitations; firstly, *inspre* was fit to the entire matrix of causal estimates; despite making use of standard errors for inverse weighting of the graphical lasso operation, sensitivity experiment result integration is not currently supported outside of phenotype pruning. Therefore, SNP heterogeneity, horizontal pleiotropy, and other factors violating core MR assumptions covered by our sensitivity experiments should be considered in the interpretation of direct causal estimates. Secondly, we made use of entirely European ancestry summary statistics for all phenotypes; further experiments are required to reproduce estimates in other varying populations. Thirdly, our imaging phenotype summary statistics were derived from a population of individuals ranging in age from ≈ 45 to ≈ 69; thus, significant instruments for these phenotypes index brain variation in a limited age range. Additional research is required to relate variation in this age range to variation in the same regions at clinically relevant timepoints where psychiatric onset is more frequent. Finally, the falsifiability of MR estimates is challenging for complex traits; future research should focus on understanding how brain phenotype variation induced by other means correlates with variation induced by genotype, thereby establishing gene-environment equivalence [52].

We carried out forward and reverse MR between 246 IDPs and 10 psychiatric disorders, finding 48 IDP-disorder causal pairs surviving multiple testing corrections and sensitivity experiments. Our results indicate that psychiatric disorders with partially shared genetic architectures have vastly different brain variation causal profiles in both the marginal effects and estimated direct causal effects spaces. We find evidence that variation in IDPs affects disorder risk more often than vice versa across solutions. Our results highlight multiple future lines of inquiry, including the effects of contrast intensity on substance use disorders, and demonstrate that shared genetic liability across disorders does not always imply shared causal factors indexed by genetic data. These findings have implications for developing informed causal models of psychiatric disorder pathology and may shed light on future intervention strategies by understanding the cellular changes underlying common brain variation.

## Supporting information

STROBE-MR document

## Data Availability

All data produced in the present study are available in the companion app and upon reasonable request.

https://oconnell-s.shinyapps.io/app_with_brain/

## 5 Acknowledgements

Research was conducted with the financial support of NIMH R01MH130879 “Delineating the network effects of mental disorder-associated variants using convex optimization methods” (PI David Knowles).

## 7 AI disclosure statement

Claude Opus 5.5 was used to automate development of the companion app, but changed no underlying code; all scripts and analysis were originally generated. The authors manually reviewed all content generated by AI thoroughly and accept all responsibility for its content.

