## Supplementary material for "Divergent Effects of Neuroanatomical Variation on Psychiatric Disorders Estimated by Mendelian Randomization": STROBE-MR document

**STROBE-MR checklist of recommended items to address in reports of Mendelian randomization studies**^1^ ^2^

**Text from the manuscript is enclosed in double quotation marks (“”), with added details provided outside quotation marks where relevant.**

| **Item No.** | **Section** | **Checklist item** | **Page No.** | **Relevant text from manuscript** |
| --- | --- | --- | --- | --- |
| 1 | **TITLE and ABSTRACT** | Indicate Mendelian randomization (MR) as the study’s design in the title and/or the abstract if that is a main purpose of the study | 1 | **Divergent Effects of Neuroanatomical Variation on Psychiatric Disorders Estimated by Mendelian Randomization (title).** |
|  | **INTRODUCTION** |  |  |  |
| 2 | **Background** | Explain the scientific background and rationale for the reported study. What is the exposure? Is a potential causal relationship between exposure and outcome plausible? Justify why MR is a helpful method to address the study question | 2 | “Understanding how the brain affects psychiatric presentation, and conversely how neuroanatomy can influence psychiatric risk is of great interest from a mechanistic and clinical perspective….”  “The measurement of SNP effects on both psychiatric disorders and neuroimaging variation presents a unique opportunity to investigate this question using Mendelian randomization (MR) [12, 13]. MR approaches leverage SNP effects on an exposure to estimate the causal effect of an exposure on an outcome. This mitigates biases and confounding arising from observational experimental frameworks by exploiting the random segregation of alleles at birth within populations, thus mimicking a randomized controlled trial. This is especially useful in the context of neuroimaging and psychiatry, as alternate causal experiment frameworks are infeasible [14].” |
| 3 | **Objectives** | State specific objectives clearly, including pre-specified causal hypotheses (if any). State that MR is a method that, under specific assumptions, intends to estimate causal effects | 1,2 | “Here, we investigate three related ideas using MR analyses which can inform our understanding of how psychiatric disorders interact with neuroanatomy. We aim to quantify 1) the extent to which variation in neuroanatomical measures affects psychiatric outcomes, 2) the extent to which psychiatric disorders affect neuroanatomical variation, and 3) the similarity of estimated causal neuroimaging profiles across genetically-similar psychiatric disorders. To this end, we carried out large-scale,robust, bi-directional MR analysis across heritable brain imaging phenotypes and ten common psychiatric disorders with partially-shared genetic architectures: bipolar disorder (BD), schizophrenia (SCZ),major depressive disorder (MDD), attention-deficit hyperactivity disorder (ADHD), alcohol use disorder (AUD), tobacco use disorder (TUD), cannabis use disorder (CUD), generalized anxiety disorder (ANX), post-traumatic stress disorder (PTSD), and suicidal behavior (SB)”.  “The successful application of MR is dependent on three assumptions: the relevance criterion, whereby genetic instruments are strongly associated with exposures; 2) independence, whereby the genetic instrument is only associated with the outcome via the exposure; and 3) the exclusion restriction, whereby genetic instruments are independent of factors that affect the outcome. We followed the STROBE (Strengthening the Reporting of Observational Studies in Epidemiology)-MR guidelines to ensure robustness of our results” |
|  | **METHODS** |  |  |  |
| 4 | **Study design and data sources** | Present key elements of the study design early in the article. Consider including a table listing sources of data for all phases of the study. For each data source contributing to the analysis, describe the following: | 2 | “We obtained GWAS summary statistics from [24] for 235 brain imaging phenotypes from the UK Biobank. We arrived at 246 brain imaging phenotypes by taking the same panel of phenotypes in [25]; secondly, we used Claude to identify potentially redundant IDPs that capture the same information. Claude identified 54 potential duplicate IDPs which mainly indexed the same brain measure across different atlases (Table S1). These potential duplicates were removed after manual review; namely, entries deemed to be capturing the same information using different atlases were pruned, with one being kept. For instance, we kept only entries from the Desikan-Killiany-Tourville atlas, and only kept tractography measures estimated using ProbtrackX. For ten psychiatric disorders, we downloaded summary statistics from their associated publications from the Psychiatric Genomics Consortium (PGC) (Table 1). The phenotypes are described in Table 1. Each psychiatric GWAS defined cases according to internationally recognized clinical standards, such as the Diagnostic and Statistical Manual of Mental Disorders [27] or international classification of disease codes. All GWAS comprised individuals of European genetic ancestries. Instruments (i.e., genetic variants) were chosen by clumping summary statistics with PLINK 1.9 against the Haplotype Reference Consortium European Population reference with the following parameters: LD r2 > 0.001, window size 10, 000 kb, P ≤ 5e−8 [28]. Phenotypes with greater than 10 instruments were kept for MR. For brain imaging measures, SNP coefficients represented the dosage effect of the effect allele with standardized unit differences on the imaging measure. For each psychiatric condition, SNP coefficients describe the natural logarithm dosage effect of the effect allele on the odds of the disorder. Our total phenotype count for bidirectional MR was 245 (235 brain phenotypes plus ten psychiatric disorders). “  **Table 1** in the text details the source, effective sample size, number of valid clumped instruments, and mean F statistic of each psychiatric disorder GWAS. |
|  | a) | Setting: Describe the study design and the underlying population, if possible. Describe the setting, locations, and relevant dates, including periods of recruitment, exposure, follow-up, and data collection, when available. | 2 | All samples emanated from primarily European cohorts (all brain imaging phenotype GWAS emanated from European ancestry individuals from the UK BioBank; all psychiatric disorders GWAS summary statistics contained only individuals of European ancestry).  Details on UK Biobank study design can be found in <https://www.ukbiobank.ac.uk/media/gnkeyh2q/study-rationale.pdf>.  Ascertainment of all psychiatric cases for PGC GWAS can be found in their associated supplementary notes (Table 1 in text). |
|  | b) | Participants: Give the eligibility criteria, and the sources and methods of selection of participants. Report the sample size, and whether any power or sample size calculations were carried out prior to the main analysis | 2 | “The phenotypes are described in Table 1. Each psychiatric GWAS defined cases according to internationally recognized clinical standards, such as the Diagnostic and Statistical Manual of Mental Disorders [27] or international classification of disease codes. All GWAS comprised individuals of European genetic ancestries. ”  Participants from the UK Biobank are primarily aged 40-69, and GWAS were performed on individuals of European ancestry, with an overall sample size of 33,224. Further participant and cohort details can be found in the supplement of <https://pmc.ncbi.nlm.nih.gov/articles/PMC7610742>; we also reported effective sample sizes of each psychiatric phenotype in **Table 1**. |
|  | c) | Describe measurement, quality control and selection of genetic variants | 2 | “Instruments (i.e., genetic variants) were chosen by clumping summary statistics with PLINK 1.9 against the Haplotype Reference Consortium European Population reference with the following parameters: LD r2 > 0.001, window size 10, 000 kb, P ≤ 5e−8 [28]. Phenotypes with greater than 10 instruments were kept for MR.”.  “We carried out Generalized Summary Mendelian Randomization using the GSMR2 package [32] for every forward and reverse pair of phenotypes, totaling 59,780 independent tests with the following parameters: heterogeneity in dependent instruments (HEIDI) p-value threshold = 0.01, LD r2 threshold = 0.05, LD false discovery rate (FDR) threshold = 0.05. ” |
|  | d) | For each exposure, outcome, and other relevant variables, describe methods of assessment and diagnostic criteria for diseases | 2 | “Each psychiatric GWAS defined cases according to internationally recognized clinical standards, such as the Diagnostic and Statistical Manual of Mental Disorders [27] or international classification of disease codes”  MRI assessment details can be found in detail in <https://www.nature.com/articles/s41593-021-00826-4> and <https://www.nature.com/articles/s41586-018-0571-7>. Briefly, the ~33k individuals included in the UKB imaging release comprise the first and second wave release of an ongoing multimodal neuroimaging data capture of approximately 100 thousand healthy UKB participants. Further details on ascertainment can be found in the following: <https://www.nature.com/articles/nn.4393>. |
|  | e) | Provide details of ethics committee approval and participant informed consent, if relevant | NA | Details on UKB participant ethics are detailed in <https://www.ukbiobank.ac.uk/learn-more-about-uk-biobank/about-us/ethics>, and individual cohort ethics information is detailed in the supplement of <https://www.nature.com/articles/s41588-021-00857-4>. GWAS summary statistics contain no identifiable information about participants, and thus require no institutional ethical approval to analyse. |
| 5 | **Assumptions** | Explicitly state the three core IV assumptions for the main analysis (relevance, independence and exclusion restriction) as well assumptions for any additional or sensitivity analysis | 2 | “The successful application of MR is dependent on three assumptions: the relevance criterion, whereby genetic instruments are strongly associated with exposures; 2) independence, whereby the genetic instrument is only associated with the outcome via the exposure; and 3) the exclusion restriction, whereby genetic instruments are independent of factors that affect the outcome [30]. We followed the STROBE (Strengthening the Reporting of Observational Studies in Epidemiology)-MR guidelines to ensure robustness of our results [31]. We calculated F -statistics per phenotype using their valid instruments to test for the presence of weak instrument bias. ”  “We carried out a suite of sensitivity analyses, including leave-one-instrument-out experiments, negative controls, and multiple other MR methods using the TwoSampleMR package [33]. Briefly, these methods included the inverse-variance weighted method, the simple mode, the weighted mode, the weighted median, and MR-Egger regression [34, 35, 36, 37]. Our negative control experiments used every significant exposure per pair in a test of phenotype effect on natural hair color [38, 39]. Finally, we carried out heterogeneity tests where applicable using the mr heterogeneity function to determine whether or not the Egger intercept was significant. We developed an R shiny app to summarize all sensitivity experiments (Supplementary Materials, [40])” |
| 6 | **Statistical methods: main analysis** | Describe statistical methods and statistics used |  |  |
|  | a) | Describe how quantitative variables were handled in the analyses (i.e., scale, units, model) | 2 | “For brain imaging measures, SNP coefficients described the dosage effect of the effect allele with standardized unit differences on the relevant exposure; for each psychiatric condition, SNP coefficients describe the natural logarithm dosage effect of the effect allele on the odds of the outcome.” |
|  | b) | Describe how genetic variants were handled in the analyses and, if applicable, how their weights were selected | 2 | “We carried out Generalized Summary Mendelian Randomization using the GSMR2 package [32] for every forward and reverse pair of phenotypes, totaling 65,280 independent tests with the following parameters: heterogeneity in dependent instruments (HEIDI) p-value threshold = 0.01, LD r2 threshold = 0.05, LD false discovery rate (FDR) threshold = 0.05. ”  “Instruments were chosen by clumping summary statistics with PLINK 1.9 against the Haplotype Reference Consortium European Population reference with the following parameters: LD r2 > 0.001, window size 10, 000 kb, P ≤ 5e−8 [30].”  Briefly, GSMR2 carries out a test for pleiotropy of significant instruments by making use of LD information from an external panel of haplotypes. For a given exposure, any instrument SNPs in LD above a certain threshold demonstrating effect heterogeneity are removed, and the inverse of instrument variance is used to weight causal estimates. |
|  | c) | Describe the MR estimator (e.g. two-stage least squares, Wald ratio) and related statistics. Detail the included covariates and, in case of two-sample MR, whether the same covariate set was used for adjustment in the two samples | 2 | “We calculated F -statistics per phenotype using their valid instruments to test for the presence of weak instrument bias. We carried out Generalized Summary Mendelian Randomization using the GSMR2 package [32] for every forward and reverse pair of phenotypes, totaling 65,280 independent tests with the following parameters: heterogeneity in dependent instruments (HEIDI) p-value threshold = 0.01, LD r2 threshold = 0.05, LD false discovery rate (FDR) threshold = 0.05.“  For each psychiatric GWAS, each cohort carried out an additive logistic regression covarying for variable numbers of principal components (more details available in Table 1 citations). The UKB GWAS was constrained to individuals of European ancestry, and covaried for the first 40 UKB principal components, age, head size, sex, head motion during functional MRI, scanner table position, imaging center, and scan-date-related slow drifts. The data was regressed against these variables and the ’deconfounded’ outputs were regressed against variants. |
|  | d) | Explain how missing data were addressed | NA | Exposure SNPs not present in the outcome summary statistics were removed as instruments. |
|  | e) | If applicable, indicate how multiple testing was addressed | 2 | “We corrected for multiple testing using the Benjanini-Hochberg method and set our significance threshold at Q ≤ 0.01.” |
| 7 | **Assessment of assumptions** | Describe any methods or prior knowledge used to assess the assumptions or justify their validity | 1, Supplementary Table 4 | We used instruments significantly associated with exposures at P<5e-8 (relevance criterion) and checked their F-statistics to ensure that all variants had values greater than 10. Instruments violating the independence criterion were removed via application of the HEIDI test from GSMR2, which is explained in detail in the Methods section of <https://www.nature.com/articles/s41467-017-02317-2>. We also carried out leave-one-out analyses to test the validity of the independence criterion. We carried out a range of sensitivity analyses to test the validity of the exclusion restriction criterion, including negative control experiments to detect population stratification and heterogeneity tests. All sensitivity analyses are included in the Web app companion to this paper. |
| 8 | **Sensitivity analyses and additional analyses** | Describe any sensitivity analyses or additional analyses performed (e.g. comparison of effect estimates from different approaches, independent replication, bias analytic techniques, validation of instruments, simulations) | 2/3 | “We calculated F -statistics per phenotype using their valid instruments to test for the presence of weak instrument bias, ensuring that every phenotype had a mean F -statistic of ≥ 10 (Table 1, Web app). We carried out Generalized Summary Mendelian Randomization using the GSMR2 package [32] for every forward and reverse pair of phenotypes, totaling 65,280 independent tests with the following parameters: heterogeneity in dependent instruments (HEIDI) p-value threshold = 0.01, LD r2 threshold = 0.05, LD false discovery rate (FDR) threshold = 0.05. As detailed in [25], we used the discovery set from [24] (N ≈ 22, 000) for every exposure experiment and the replication set (N ≈ 11, 000) for every outcome experiment to eliminate sample overlap in brain-to-brain experiments. For consistency, we also used the discovery set for experiments where psychiatric disorders were the outcome and the replication set for experiments where psychiatric disorders were the exposure. We corrected for multiple testing using the Benjamini-Hochberg method and set our significance threshold at q ≤ 0.01. We carried out a suite of sensitivity analyses, including leave-one-instrument-out experiments, negative controls, and multiple other MR methods using the TwoSampleMR package [33]. Briefly, these methods included the inverse-variance weighted method, the simple mode, the weighted mode, the weighted median, and MR-Egger regression [34, 35, 36, 37]. Our negative control experiments used every significant exposure per pair in a test of phenotype effect on natural hair color [38, 39]. Finally, we carried out heterogeneity tests where applicable using the mr heterogeneity function to determine whether or not the Egger intercept was significant. We developed an R shiny app to summarize all sensitivity experiments (Supplementary Materials, [40])”  We used the most up-to-date summary statistics for brain imaging phenotypes, so an independent replication cohort is not available. We also made use of the most up-to-date summary statistics for each psychiatric disorder. |
| 9 | **Software and pre-registration** |  |  |  |
|  | a) | Name statistical software and package(s), including version and settings used | Throughout manuscript. | **We made use of the following package versions in R:**  R, 4.3.1  inspre, 0.0.0.9000  TwoSampleMR, 0.6.7  gsmr2, 1.1.1  **In python, we made use of the following packages and versions:**  Python 3.13  numpy,1.26.4  pandas, 2.1.4  scikit-learn, 1.2.2  scipy, 1.11.4  matplotlib, 3.9  networkx, 3.3 |
|  | b) | State whether the study protocol and details were pre-registered (as well as when and where) | NA |  |
|  | **RESULTS** |  |  |  |
| 10 | **Descriptive data** |  |  |  |
|  | a) | Report the numbers of individuals at each stage of included studies and reasons for exclusion. Consider use of a flow diagram | 4,5 | All psychiatric phenotype effective sample sizes are reported in Table 1. A flowchart of methods is attached in Figure 1.  In the UKB neuroimaging GWAS, individuals not of European ancestry and related individuals were excluded from further analysis (total starting sample size = 39,691, final set = 33,224). More details on this procedure can be found in the associated GWAS at <https://pmc.ncbi.nlm.nih.gov/articles/PMC7610742/>.  “We arrived at 246 brain imaging phenotypes by taking the same panel of phenotypes in [25]; secondly, we used Claude to identify potentially redundant phenotypes that capture the same information … ” |
|  | b) | Report summary statistics for phenotypic exposure(s), outcome(s), and other relevant variables (e.g. means, SDs, proportions) | Supplementary table 1 | We have assembled F-statistics for each phenotype in the supplementary app (with psychiatric F statistics attached in Table 1 in the manuscript). |
|  | c) | If the data sources include meta-analyses of previous studies, provide the assessments of heterogeneity across these studies | 5 | “Finally, we carried out heterogeneity tests where applicable using the mr heterogeneity function to determine whether or not the Egger intercept was significant. “ |
|  | d) | For two-sample MR:  i.  Provide justification of the similarity of the genetic variant-exposure associations between the exposure and outcome samples  ii.  Provide information on the number of individuals who overlap between the exposure and outcome studies | i)NA  ii) P2 | i) The UKB genetic data was imputed using a mixture of HRC and UK10K haplotype reference panels; all PGC GWAS were also imputed using the HRC reference panel. Additionally, participants from both cohorts are of European ancestry, and thus similar allele frequencies are expected.  ii) For each psychiatric disorder phenotype, we made use of European ancestry summary statistics that did not contain the UK Biobank. Thus, we expect no sample overlap. |
|  | **Main results** |  |  |  |
|  | a) | Report the associations between genetic variant and exposure, and between genetic variant and outcome, preferably on an interpretable scale | Web app | All phenotype F statistics are accessible in the supplementary materials. |
|  | b) | Report MR estimates of the relationship between exposure and outcome, and the measures of uncertainty from the MR analysis, on an interpretable scale, such as odds ratio or relative risk per SD difference | ,  4, Fig 2 | “We found 22,831 FDR-significant estimated causal pairs at Q ≤ 0.01. Of these pairs, 238 contained a psychiatric disorder as either an exposure or an outcome (but not both an exposure and an outcome). Ten pairs of 238 indexed the effect of a psychiatric disorder on a brain imaging phenotype (Figure 2A). We observed that 6 pairs spanned three distinct brain regions across disorders (parstriangularis, internal capsule, and lateral occipital cortex). Increased genetic liability to MDD and ADHD was associated with decreased contrast intensity in the left and right hemispheric parstriangularis respectively (βliab = −0.327[95%CI : −0.539, −0.115]; βliab = −0.332[95%CI : −0.538, −0.125]). Similarly, increased genetic liability to MDD and ADHD respectively is associated with increased mean orientation dispersion index in the right and left hemispheric internal capsule (Figure 2A, 2B; βliab = 0.339[95%CI : 0.126, 0.551]; βliab = 0.396[95%CI : 0.195, 0.598]). Increased genetic liability to SCZ was associated with increased white-gray matter intensity in the right and left hemispheric lateraloccipital (Figure 2A). However, sensitivity experiments revealed that significant disorder on brain imaging phenotype effects may be in violation of one or more MR assumptions (https://oconnell-s.shinyapps.io/app_with_brain/). Specifically, we found that MDD and ADHD had significant estimated effects on natural hair color, suggesting that instruments associated with both exposures may be subject to cryptic population stratification or horizontal pleiotropy; SCZ and PTSD effects lost significance upon exclusion of a single SNP; only the SB effects on fractional anisotropy in the superior cerebellar peduncle and contrast intensity in the left hemispheric insula survived all sensitivity experiments (Figure 2A,2B, βliab = −0.457[95%CI : −0.744, −0.169]; βliab = 0.479[95%CI : 0.188, 0.769],respectively). We summarized all pair results across 6 applied MR methods and all sensitivity experiments in a Shiny app (https://oconnell-s.shinyapps.io/app_with_brain/).”. |
|  | c) | If relevant, consider translating estimates of relative risk into absolute risk for a meaningful time period | NA |  |
|  | d) | Consider plots to visualize results (e.g. forest plot, scatterplot of associations between genetic variants and outcome versus between genetic variants and exposure) | Fig 2, Web app |  |
| 12 | **Assessment of assumptions** |  |  |  |
|  | a) | Report the assessment of the validity of the assumptions | 4, Web app | “Specifically, we found that MDD and ADHD had significant estimated effects on natural hair color, suggesting that instruments associated with both exposures may be subject to cryptic population stratification or horizontal pleiotropy; SCZ and PTSD effects lost significance upon exclusion of a single SNP”  Our web app summarizes all sensitivity experiments. |
|  | b) | Report any additional statistics (e.g., assessments of heterogeneity across genetic variants, such as *I^2^*, Q statistic or E-value) | Web app | Our web app contains information on Cochran’s Q statistic for every FDR-significant pair. |
| 13 | **Sensitivity analyses and additional analyses** |  |  |  |
|  | a) | Report any sensitivity analyses to assess the robustness of the main results to violations of the assumptions | 4,5, web app | “After applying sensitivity experiments, we found that 48 pairs were robust to all applied tests. Namely, we found 18 effectors of AUD, 7 effectors of MDD, 5 effectors of BD, and 4 effectors of PTSD. We summarized results in an interactive brain dashboard which facilitates the visualization of several disorders at once using ggseg (<https://oconnell-s.shinyapps.io/app_with_brain/>, Brain 3D tab). Namely, we found that increased genetic liability to increased contrast intensity in the left hemispheric supramarginal and right hemispheric precentral was associated with increased odds of AUD in 5 out of 6 considered MR methods. However, we note that the heterogeneity of both sets of instruments was significant as estimated from Cochran’s Q statistic; despite this, both pairs did not have significant Egger intercepts (and were statistically significant in Egger regression, (https://oconnell-s.shinyapps.io/app_with_brain/).” |
|  | b) | Report results from other sensitivity analyses or additional analyses | 4 | “Next, we performed meta-analyses of disorder effects on brain categories and vise-versa using a random effects model (Figure 3). We restricted this analysis to the five most ubiquitous categories in terms of number of phenotypes (cortical area, regional and tissue volume, cortical grey-white contrast, cortical area, WM tract diffusivity, and WM tract ICVF) along with all brain phenotypes. We observed that increased genetic liability to AUD was associated with significant differences in 5 out of 6 categories (only non-significant estimated effect: regional and tissue volume). We observed the same pattern in the opposite direction, with increases across category values associated with significantly increased or decreased genetic liability to AUD (Figure 3). We also observed that increased genetic liability to MDD was associated with significant differences in every category except cortical area; conversely, increased category values were associated with significant differences in genetic liability to MDD across every considered category. We observed several bidirectional category-disorder relationships; for instance, increased genetic liability to AUD was associated with overall increases in cortical area, whereas genetically-predicted increases in cortical area were protective for AUD (Figure 3). Overall, we found that genetically-predicted differences across all brain phenotypes were estimated to have significant effects on every disorder except SCZ. After correcting for multiple testing with a Bonferroni adjustment, we found 22 significant effects of categories on disorders, and 23 significant effects of disorders on categories”. |
|  | c) | Report any assessment of direction of causal relationship (e.g., bidirectional MR) | 2 | “We carried out Generalized Summary Mendelian Randomization using the GSMR2 package [33] for every forward and reverse pair of phenotypes…” |
|  | d) | When relevant, report and compare with estimates from non-MR analyses | NA |  |
|  | e) | Consider additional plots to visualize results (e.g., leave-one-out analyses) | Web app | Plots of all sensitivity analyses are available in the web app companion. |
|  | **DISCUSSION** |  |  |  |
| 14 | **Key results** | Summarize key results with reference to study objectives | 5 | “We carried out over $59,000$ MR tests on psychiatric disorders and brain imaging phenotypes in compliance with MR-STROBE guidelines and found $228$ disorder-brain phenotype pairs that survived stringent multiple testing corrections ($Q\leq0.01$). We observed 10 significant disorder-on-brain phenotype effects compared to 228 significant brain phenotype-on-disorder effects (Figure 2). After an array of sensitivity experiments, 48 pairs of our FDR-significant experiments remained, 46 of which described the effect of a brain phenotype on a disorder. Increased genetic liability to suicidality was associated with increased grey-white contrast intensity in the left hemispheric insula and decreased fractional anisotropy in the left hemispheric superior cerebellar peduncle (Figure 2A).” |
| 15 | **Limitations** | Discuss limitations of the study, taking into account the validity of the IV assumptions, other sources of potential bias, and imprecision. Discuss both direction and magnitude of any potential bias and any efforts to address them | 9 | “Our work bears several limitations; firstly, inspre was fit to the entire matrix of causal estimates; despite making use of standard errors for inverse weighting of the graphical lasso operation, sensitivity experiment result integration is not currently supported outside of phenotype pruning. Therefore, SNP heterogeneity, horizontal pleiotropy, and other factors violating core MR assumptions covered by our sensitivity experiments should be considered in the interpretation of direct causal estimates. Secondly, we made use of entirely European ancestry summary statistics for all phenotypes; further experiments are required to reproduce estimates in other varying populations. Thirdly, our imaging phenotype summary statistics were derived from a population of individuals ranging in age from $\approx45$ to $\approx69$; thus, significant instruments for these phenotypes index brain variation in a limited age range. Additional research is required to relate variation in this age range to variation in the same regions at clinically relevant timepoints where psychiatric onset is more frequent. Finally, the fasfiability of MR estimates is challenging for complex traits; future research should focus on understanding how brain phenotype variation induced by other means correlates with variation induced by genotype, thereby establishing gene-environment equivalence” |
| 16 | **Interpretation** |  |  |  |
|  | a) | Meaning: Give a cautious overall interpretation of results in the context of their limitations and in comparison with other studies | 5,9 | “Recent studies have described increased grey-white contrast as an indication of reduced intracortical myelin. A recent GWAS of grey-white contrast in over $40,000$ UKB individuals found that genes associated with this quantity are involved in neural cell development, homeostasis, and ion transport. The degree to which such cellular differences may effect substance use disorder phenotypes and other psychiatric conditions is currently unknown, and should be investigated further.“  “Increased genetic liability to suicidality was associated with increased grey-white contrast intensity in the left hemispheric insula and decreased fractional anisotropy in the left hemispheric superior cerebellar peduncle (Figure 2A). A previous review observed inconsistent results in studies of white matter microstructural variation in individuals exhibiting suicidal behaviors, but decreased fractional anisotropy has been previously observed in the prefrontal cortex. A recent ENIGMA study of individuals with a history of suicide attempt also reported decreased fractional anisotropy across multiple regions relative to clinical controls. However, this study did not directly measure fractional anisotropy in the cerebellar peduncle, making direct comparison difficult. Decreased fractional anisotropy can be interpreted as increased isotropy of water molecules in that region, implying decreased cellular organization; however, studies investigating the coincidence of fractional anisotropy changes with psychiatric disorders are limited. Additionally, the downstream consequences of white matter microstructural disorganization in the cerebellar peduncle are currently unknown. Increased grey-white contrast (interpreted as the sharpness of the structural boundary between grey matter and white matter) has been postulated to represent altered myelination or cellular abundance, and has been previously observed in both BD and SCZ cohorts. Similarly, studies of contrast differences in SB are lacking. However, the insula is thought to be an important region across multiple psychiatric disorders; a previous review observed widespread variation across studies and insula measurements between psychiatric disorders and controls. Further work is required to develop a comprehensive model of how brain variation can affect thought processes and actions in the context of psychiatry, and moreover how to triangulate other lines of evidence to falsify these results outside of the MR framework. ” |
|  | b) | Mechanism: Discuss underlying biological mechanisms that could drive a potential causal relationship between the investigated exposure and the outcome, and whether the gene-environment equivalence assumption is reasonable. Use causal language carefully, clarifying that IV estimates may provide causal effects only under certain assumptions | 5,8 | “Recent studies have described increased grey-white contrast as an indication of reduced intracortical myelin. A recent GWAS of grey-white contrast in over  $40,000$ UKB individuals found that genes associated with this quantity are involved in neural cell development, homeostasis, and ion transport. The degree to which such cellular differences may effect substance use disorder phenotypes and other psychiatric conditions is currently unknown, and should be investigated further.”  “ Increased grey-white contrast (interpreted as the sharpness of the structural boundary between grey matter and white matter) has been postulated to represent altered myelination or cellular abundance, and has been previously observed in both BD and SCZ cohorts. Similarly, studies of contrast differences in SB are lacking. However, the insula is thought to be an important region across multiple psychiatric disorders; a previous review observed widespread variation across studies and insula measurements between psychiatric disorders and controls. Further work is required to develop a comprehensive model of how brain variation can affect thought processes and actions in the context of psychiatry, and moreover how to triangulate other lines of evidence to falsify these results outside of the MR framework.” |
|  | c) | Clinical relevance: Discuss whether the results have clinical or public policy relevance, and to what extent they inform effect sizes of possible interventions | 8 | “These findings have implications for developing informed causal models of psychiatric disorder pathology and may shed light on future intervention strategies by understanding the cellular changes underlying common brain variation.” |
| 17 | **Generalizability** | Discuss the generalizability of the study results (a) to other populations, (b) across other exposure periods/timings, and (c) across other levels of exposure | 10 | “Our work bears several limitations; firstly, inspre was fit to the entire matrix of causal estimates; despite making use of standard errors for inverse weighting of the graphical lasso operation, sensitivity experiment result integration is not currently supported outside of phenotype pruning. Therefore, SNP heterogeneity, horizontal pleiotropy, and other factors violating core MR assumptions covered by our sensitivity experiments should be considered in the interpretation of direct causal estimates. Secondly, we made use of entirely European ancestry summary statistics for all phenotypes; further experiments are required to reproduce estimates in other varying populations. Thirdly, our imaging phenotype summary statistics were derived from a population of individuals ranging in age from $\approx45$ to $\approx69$; thus, significant instruments for these phenotypes index brain variation in a limited age range. Additional research is required to relate variation in this age range to variation in the same regions at clinically relevant timepoints where psychiatric onset is more frequent. Finally, the fasfiability of MR estimates is challenging for complex traits; future research should focus on understanding how brain phenotype variation induced by other means correlates with variation induced by genotype, thereby establishing gene-environment equivalence” |
|  | **OTHER INFORMATION** |  |  |  |
| 18 | **Funding** | Describe sources of funding and the role of funders in the present study and, if applicable, sources of funding for the databases and original study or studies on which the present study is based | 11 | “Research was conducted with the financial support of NIMH R01MH130879 “Delineating the network effects of mental disorder-associated variants using convex optimization methods” (PI David Knowles).” |
| 19 | **Data and data sharing** | Provide the data used to perform all analyses or report where and how the data can be accessed, and reference these sources in the article. Provide the statistical code needed to reproduce the results in the article, or report whether the code is publicly accessible and if so, where | NA | All summary statistics and software used in this analysis are publicly available. PGC summary statistics are available on the PGC download page (https://pgc.unc.edu/for-researchers/download-results/). UKBB neuroimaging summary statistics are available for download on the BIG40 website (<https://open.win.ox.ac.uk/ukbiobank/big40/)>. |
| 20 | **Conflicts of Interest** | All authors should declare all potential conflicts of interest | NA |  |

This checklist is copyrighted by the Equator Network under the Creative Commons Attribution 3.0 Unported (CC BY 3.0) license.

1.	Skrivankova VW, Richmond RC, Woolf BAR, Yarmolinsky J, Davies NM, Swanson SA, et al. Strengthening the Reporting of Observational Studies in Epidemiology using Mendelian Randomization (STROBE-MR) Statement. JAMA. 2021;under review.

2.	Skrivankova VW, Richmond RC, Woolf BAR, Davies NM, Swanson SA, VanderWeele TJ, et al. Strengthening the Reporting of Observational Studies in Epidemiology using Mendelian Randomisation (STROBE-MR): Explanation and Elaboration. BMJ. 2021;375:n2233.
